# Real-World Use Of Anti-Amyloid Therapies in Latin America: A Multicenter Cohort from Brazil

**DOI:** 10.64898/2026.12.04.26369689

**Authors:** Diogo Haddad Santos, Carolina B. Moura, Wyllians V. Borelli, Pedro Schmidt dos R. M. Figueiredo, Matheus Kormanski, Ana Carolina Gomes, Sephora Almeida, João Henrique Reis Duque Estrada, Anderson Matheus Pereira da Silva, Natália Juliana Nardelli Gonçalves, Livia Avallone, Henrique Cal, Nathane Braga S. Rezende, Marcos Ravi Figueiredo, Alexandra Seide Cardoso, Viviane Carvalho Crelier, Flavia de Aguiar Machado, Raquel Quimas Molina da Costa, Eduardo R. Zimmer, Ivan Okamoto, Fernanda Tovar-Moll, Gabriel R. de Freitas

**Affiliations:** Instituto de Ensino e Pesquisa Dasa (IEPD), São Paulo, SP, Brazil; Diagnósticos da América S.A. (Dasa), São Paulo, SP, Brazil; Division of Neurology, Memory Hub, São Paulo, SP, Brazil; Memory Center, Hospital Moinhos de Vento, Porto Alegre, RS, Brazil; Department of Morphological Sciences, Universidade Federal do Rio Grande do Sul (UFRGS), Porto Alegre, RS, Brazil; Graduate Program in Medical Sciences, UFRGS, Porto Alegre, RS, Brazil; Neurology Service, Universidade Federal Fluminense (UFF), Niterói, RJ, Brazil; Alta Diagnósticos, Dasa, Rio de Janeiro, RJ, Brazil; Hospital Copa D’Or, Rede D’Or, Rio de Janeiro, RJ, Brazil; Department of Physiology and Pharmacology, Bioscience Center, Federal University of Pernambuco (UFPE), Recife, PE, Brazil; Division of Biostatistics and Clinical Epidemiology, Memory Hub, Cognitive and Neurodegenerative Disorders Research Group, São Paulo, SP, Brazil; Núcleo Técnico Operacional, Dasa, São Paulo, SP, Brazil; Faculdade de Medicina, Universidade Estácio de Sá, Rio de Janeiro, RJ, Brazil; Instituto D’Or de Pesquisa e Ensino (IDOR), Rio de Janeiro, RJ, Brazil; Unidade Neurointensiva, Complexo Hospitalar de Niterói, Niterói, RJ, Brazil; Neuroscience Unit, Hospital Moinhos de Vento, Porto Alegre, RS, Brazil; Department of Pharmacology, UFRGS, Porto Alegre, RS, Brazil; Hospital de Clínicas de Porto Alegre, Porto Alegre, RS, Brazil; Hospital Israelita Albert Einstein, São Paulo, SP, Brazil

**Keywords:** Alzheimer disease, anti-amyloid monoclonal antibodies, lecanemab, donanemab, amyloid-related imaging abnormalities, real-world evidence, Brazil, Latin America

## Abstract

**Objective:** To describe the real-world use and safety of lecanemab and donanemab in Brazil.

**Methods:** Multicenter retrospective cohort of patients who received at least 1 infusion between July 2023 and October 2026 at private memory centers in 3 Brazilian states. The primary outcome was the cumulative incidence of amyloid-related imaging abnormalities (ARIA) among patients with at least 3 evaluable follow-up MRI examinations; secondary outcomes were severity, discontinuation, and associated factors.

**Results:** Of 155 patients (mean [SD] age, 73.4 [7.4] years; 62% women), 121 received donanemab (96% with modified titration) and 34 lecanemab; 3% were APOE ε4 homozygous. Among 133 patients with at least 3 evaluable follow-up MRI examinations, ARIA occurred in 16 (12.0%; 95% CI, 7.0%-18.8%): ARIA-E in 7.5% and ARIA-H in 9.8%, with similar rates for both antibodies. ARIA-E occurred in 5.3% of donanemab-treated patients on modified titration. Fourteen of 16 patients (87.5%) had their first ARIA detected by the sixth infusion; 2 (1.5%) were severe, 4 (3.0%) discontinued donanemab, and no deaths occurred. Baseline microhemorrhages were the only factor associated with ARIA (OR, 5.86; 95% CI, 1.72-19.87).

**Conclusions:** In this first Brazilian real-world cohort, ARIA was less frequent than in pivotal trials, occurred early, and rarely led to discontinuation, possibly reflecting few ε4 homozygotes and widespread modified titration. Baseline microhemorrhages were the main risk marker. Findings from private centers may not generalize to the public health system.

## Introduction

Anti–β-amyloid monoclonal antibodies modestly slow clinical progression in mild cognitive impairment and early Alzheimer’s disease and are now approved in a growing number of countries.^1^ Real-world experience with these agents is growing,^2^ with cohorts from the US^3–5^, Europe^6^, Japan^7^ and China^8^, describing their use in routine practice, including patient selection, amyloid-related imaging abnormality (ARIA) monitoring, and treatment discontinuation.

In Latin America, however, the literature has largely focused on clinicians’ perceptions of implementation barriers^9^. In Brazil, donanemab and lecanemab were approved by the national regulatory agency (Anvisa) in April 2025 and December 2025, respectively^10,11^ and are being administered mainly through private clinics and tertiary memory centers with limited reimbursement. Several features of this setting could change how these drugs perform: an admixed population in which genetic ancestry modulates the effect of *APOE* ε4 on Alzheimer pathology,^12^ uneven access to amyloid biomarkers and MRI, and cognitive screening instruments strongly influenced by education.^13–16^ How patients are selected and monitored in Brazil, and whether ARIA rates resemble those reported elsewhere, is unknown.

To date, no real-world data on these therapies have been reported from Brazil, a middle-income country where treatment is largely privately funded. In this multicenter registry, we aimed to describe the real-world use of lecanemab and donanemab in Brazilian clinical practice and to compare patient characteristics and safety outcomes with those reported in the pivotal trials.

## Methods

### Study Design

This multicenter, retrospective observational study analyzed real-world clinical, biomarker, and imaging data from patients treated with anti–β-amyloid monoclonal antibodies (donanemab or lecanemab) in Brazil. All participating sites were private specialized memory centers in the states of São Paulo, Rio de Janeiro, and Rio Grande do Sul. Enrollment closed on November 1, 2026; missing data for enrolled patients were completed through December 4, 2026.

The study followed the Declaration of Helsinki and Brazilian regulations for research involving human participants (National Health Council Resolution 466/2012). The protocol was approved by the research ethics committee of the coordinating institution in São Paulo, Brazil (CAAE 99984926.0.2001.5455). Informed consent was obtained from all patients or their legally authorized representatives. This study followed the Strengthening the Reporting of Observational Studies in Epidemiology (STROBE) reporting guideline.

### Participants

To minimize selection bias and reflect real-world practice, all patients who received at least 1 infusion of donanemab or lecanemab at the participating centers between July 2023 and October 2026 were included. Because donanemab and lecanemab were approved by Anvisa only in April 2025 and December 2025, respectively,^10,11^ patients treated before approval received the drug through importation from the United States. Of the 120 patients with a recorded date of first infusion, 29 (24%) started treatment before national approval (26 of 28 treated with lecanemab and 3 of 92 treated with donanemab). At Hospital Israelita Albert Einstein, only lecanemab-treated patients were included because donanemab data from this center are being analyzed for a separate publication. Treatment decisions were made by the treating physicians, who generally followed the appropriate use recommendations: a clinical diagnosis of mild cognitive impairment (MCI) due to Alzheimer disease (AD) or mild AD dementia, confirmation of amyloid pathology, and no contraindication on baseline brain magnetic resonance imaging (MRI).^17,18^ Adherence to these recommendations was not required for inclusion; it was recorded for each patient and is reported as a study finding.

All patients had amyloid pathology confirmed before treatment by a positive amyloid positron emission tomography (PET) scan or an abnormal cerebrospinal fluid (CSF) profile. PET scans used fluorine 18–labeled florbetaben or carbon 11–labeled Pittsburgh compound B and were assessed visually and, when available, quantified by standardized uptake value ratio (SUVR) or Centiloid scale; when the visual read was not recorded, PET was considered positive if the Centiloid value was 24 or higher or the SUVR was 1.4 or higher. An abnormal CSF profile was defined as a reduced amyloid-β 42 (Aβ42)/Aβ40 ratio or an increased phosphorylated tau 181 (p-tau181)/Aβ42 ratio, according to the cutoff of each laboratory. Plasma biomarkers (p-tau217 and the Amyloid Probability Score 2 [APS2]) were available for 43 patients (28%; APS2 in 35, p-tau217 in 12) and were considered supportive but not confirmatory.

Patients treated outside the appropriate use recommendations were retained in all analyses and described separately. This group includes patients with a global Clinical Dementia Rating (CDR) score of 2 or higher, and patients with previous exposure to another anti-amyloid antibody (eg, aducanumab). Patients whose treatment was canceled before the first infusion were excluded. Patient flow and the number of patients in each of these categories are shown in Figure 1.

**Figure 1.**
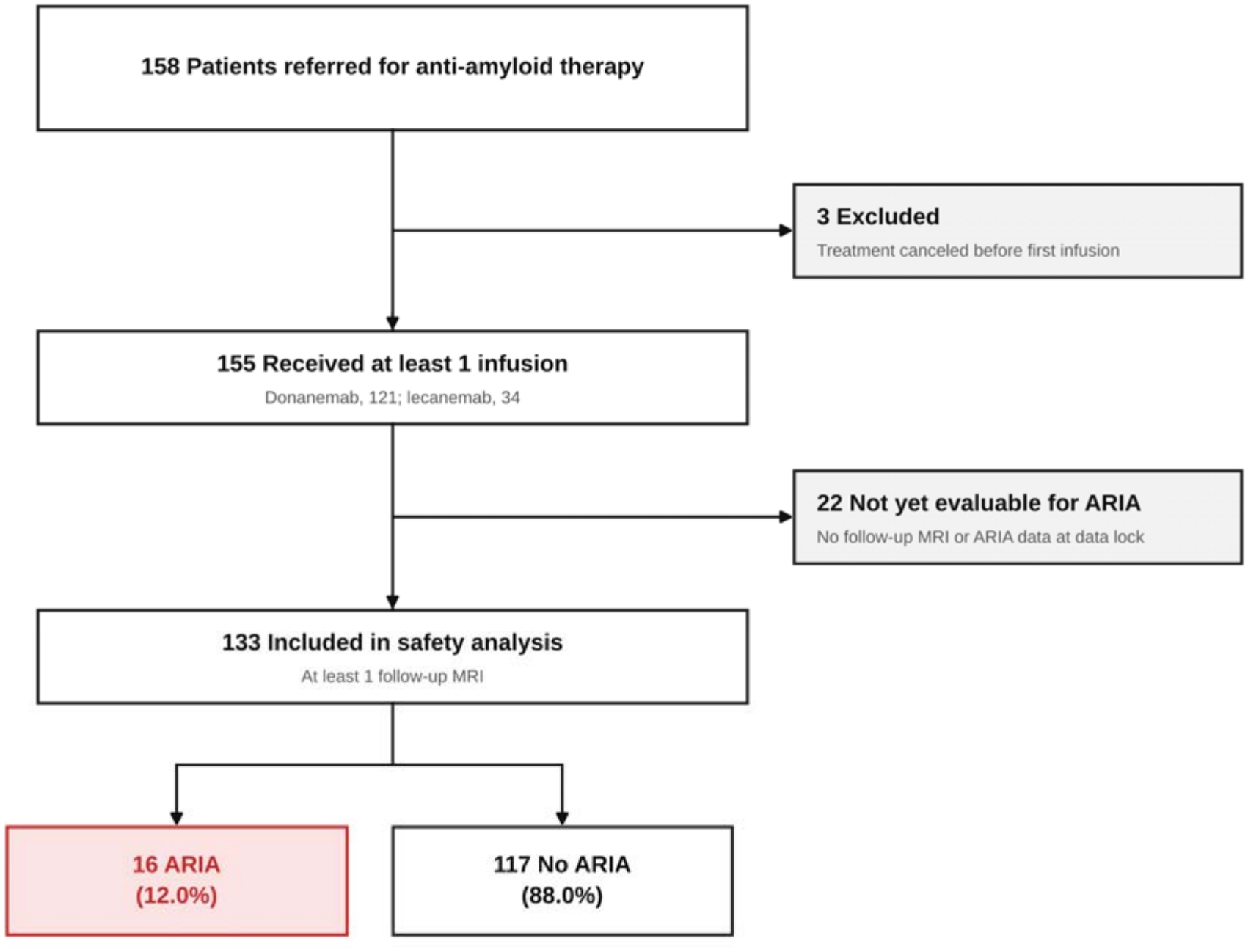
Study Flow Diagram Of 158 patients referred for anti-amyloid therapy, 3 had treatment canceled before the first infusion. The safety analysis included patients with at least 3 evaluable follow-up MRI examinations; all 22 patients not yet evaluable for ARIA were from a single center. ARIA percentages use the safety analysis population (n = 133) as the denominator. ARIA indicates amyloid-related imaging abnormalities; MRI, magnetic resonance imaging.

### Data Collection

Data were abstracted from medical records and from laboratory and imaging reports into a standardized spreadsheet shared by the participating centers, with a data dictionary defining the coding of each variable. Demographic data included age at first infusion, sex, treating center, and educational attainment; race and ethnicity were not collected. Clinical assessment included the clinical diagnosis, global CDR score, Mini-Mental State Examination (MMSE) score, and Montreal Cognitive Assessment (MoCA) scores at baseline and at 6 and 12 months; global CDR score was also recorded at 12 months. Apolipoprotein E (*APOE*) genotype was classified as ε4 noncarrier, heterozygote, or homozygote. Amyloid biomarkers were obtained from PET, CSF, and plasma. Baseline MRI was assessed for medial temporal atrophy on the Scheltens scale, number of microhemorrhages, and superficial siderosis.

Treatment data included the antibody, date of first infusion, donanemab titration schedule (standard or modified), premedication, and treatment status or reason for discontinuation. Safety data included amyloid-related imaging abnormalities (ARIA) and other adverse events, including infusion-related reactions.

### MRI Monitoring and ARIA Definitions

Safety MRI was performed according to the routine of each center, generally following the product labels (before the second, third, fourth, and seventh infusions of donanemab and before the fifth, seventh, and fourteenth infusions of lecanemab), and whenever new neurologic symptoms occurred. Scans were acquired on 1.5-T or 3-T scanners and read by local neuroradiologists.

ARIA was defined according to the Alzheimer’s Association and American Society of Neuroradiology recommendations.^19–21^ ARIA with edema or effusion (ARIA-E) was defined as new parenchymal or sulcal hyperintensity on fluid-attenuated inversion recovery imaging consistent with edema or effusion. ARIA with hemosiderin deposition (ARIA-H) was defined as new microhemorrhages or new superficial siderosis relative to the baseline MRI; microhemorrhages present at baseline were not counted as events. Radiographic severity (mild, moderate, or severe) was recorded as reported by the local neuroradiologist according to the standard ARIA-E and ARIA-H severity scales. ARIA was classified as symptomatic when new neurologic symptoms were attributed to it by the treating physician.

### Outcomes

The primary outcome was the cumulative incidence of any ARIA (ARIA-E or ARIA-H) during treatment, estimated among all patients with at least 3 evaluable follow-up MRI examinations. This criterion determined eligibility for the ARIA analyses. Patients with fewer than 3 evaluable follow-up MRI examinations remained in the treated cohort. For analyses by antibody, ARIA events were attributed to the antibody in use when the event was detected.

Secondary outcomes were the separate incidence of ARIA-E and ARIA-H, with radiographic severity and management (continuation, temporary interruption, or permanent discontinuation); infusion number at and time to first ARIA detection; ARIA incidence by donanemab titration schedule; treatment discontinuation and its reasons; non-ARIA adverse events, including infusion-related reactions; adherence to the appropriate use recommendations; and change from baseline in MoCA score at 6 and 12 months and in global CDR at 12 months.

### Statistical Analysis

Analyses were descriptive and exploratory. Continuous variables are summarized as mean (SD) and range in Table 1 and as median (IQR) in Table 3. Categorical variables are reported as number (percentage). The cumulative incidence of ARIA is reported as a proportion with an exact (Clopper-Pearson) 95% CI. Time to first ARIA was estimated with the Kaplan-Meier method and compared between antibodies with the log-rank test; event times were taken from the date of the MRI showing ARIA or, when unavailable, estimated from the infusion number (4-week intervals for donanemab and 2-week intervals for lecanemab), and patients without ARIA were censored at data lock.

**Table 1.**
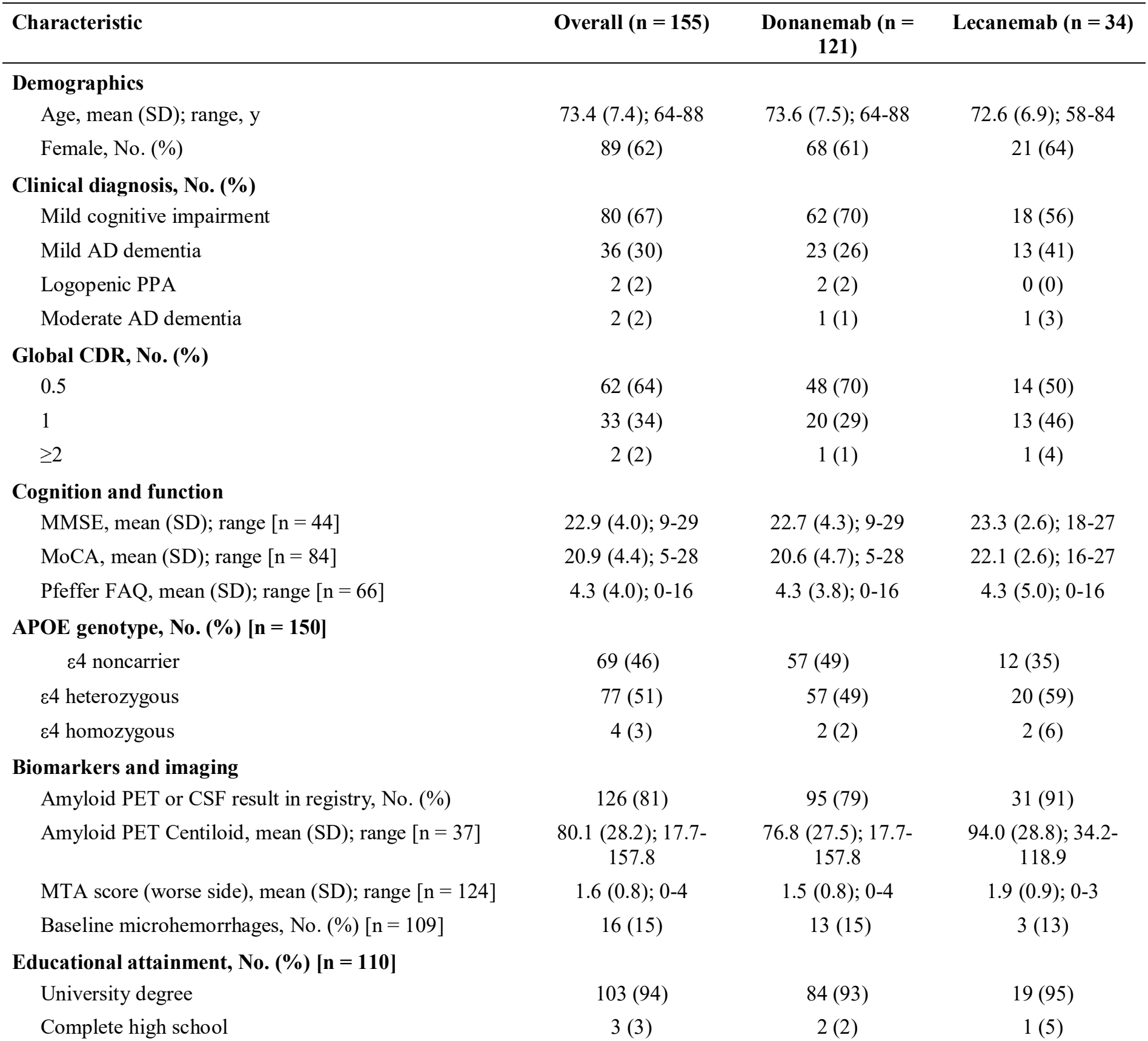
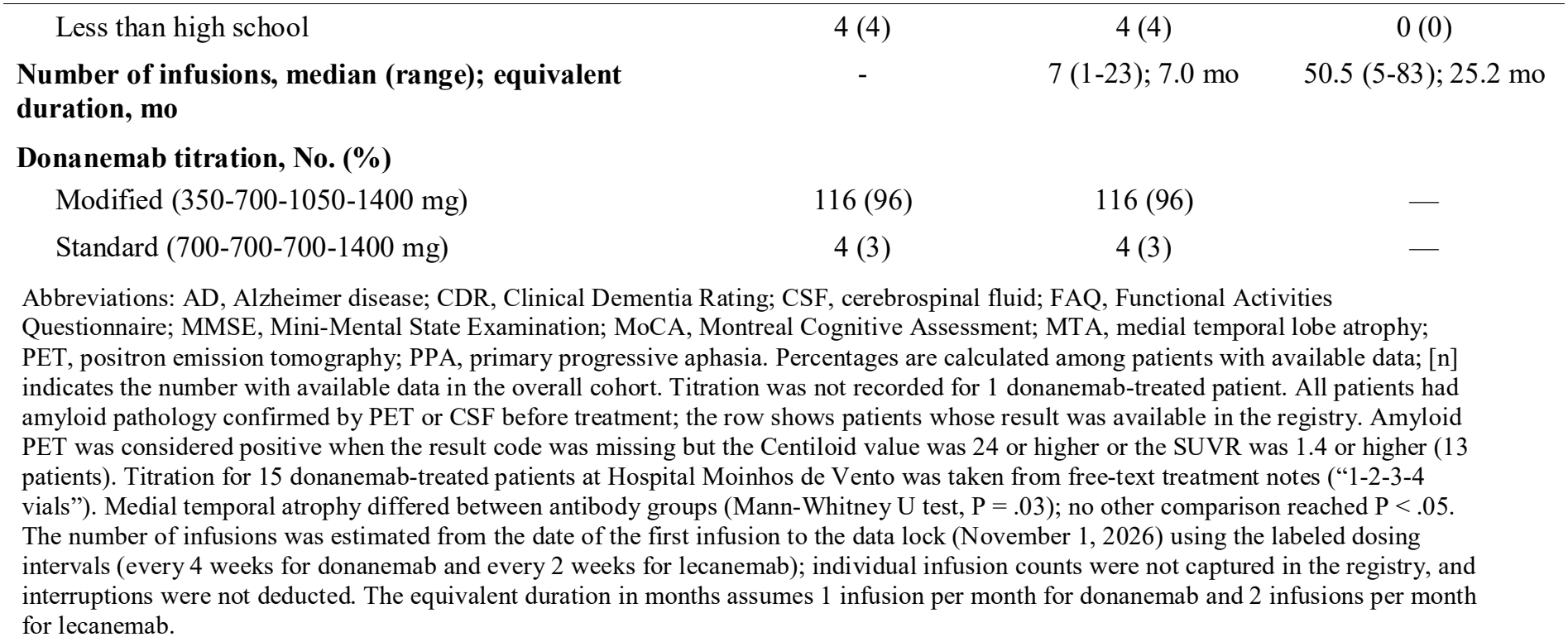
Baseline Characteristics of Patients Who Received at Least 1 Infusion.

Given the small sample and number of events, categorical variables were compared with the Fisher exact test, and continuous variables with the Mann-Whitney *U* test. Associations of baseline characteristics (*APOE* ε4 carrier status, baseline microhemorrhages, age, and antibody) with ARIA were explored with univariable Firth penalized logistic regression, with 95% CIs from the profile penalized likelihood; no multivariable model was fitted. Changes in MoCA scores were planned to be assessed with the Wilcoxon signed-rank test in patients with paired measurements. Sensitivity analyses repeated the primary outcome in patients whose amyloid PET or CSF result was available in the registry and in those with a documented global CDR score of 0.5 to 1.

Missing data were not imputed, and the denominator is reported for each variable. Two-sided *P* < .05 was considered statistically significant. Analyses were performed with R version 4.3.0 (R Foundation for Statistical Computing).

## RESULTS

### Study Population

Of 158 patients referred for anti-amyloid therapy at participating private memory centers, 3 had treatment canceled before the first infusion. The remaining 155 received at least 1 infusion and formed the study population (Figure 1). Of these, 133 (86%) had at least 3 evaluable follow-up MRI examinations and were eligible for the ARIA analyses. The remaining 22, all from a single center, had fewer than 3 evaluable follow-up MRI examinations or no ARIA data at data lock.

### Baseline Characteristics

The mean (SD) age was 73.4 (7.4) years (range, 64-88 years), and 89 of 144 patients (62%) were women (Table 1). Of the 155 patients, 121 (78%) received donanemab and 34 (22%) received lecanemab. Four patients switched antibodies during follow-up. Of the 120 patients with a documented clinical diagnosis, 80 (67%) had mild cognitive impairment, 36 (30%) had mild Alzheimer disease dementia, 2 (2%) had logopenic variant primary progressive aphasia, and 2 (2%) had moderate AD dementia. Of the 97 patients with a documented global CDR, 62 (64%) had a score of 0.5, 33 (34%) had a score of 1, and 2 (2%) had a score of 2. The mean (SD) MMSE score was 22.9 (4.0) (range, 9-29; n = 44), and the mean (SD) MoCA score was 20.9 (4.4) (range, 5-28; n = 84). Educational attainment was documented for 110 patients (71%), of whom 103 (94%) had a university degree, 3 (3%) had completed high school, and 4 (4%) had less than a high school education.

APOE genotyping was available for 150 patients (97%). Of these, 69 (46%) were ε4 noncarriers, 77 (51%) were heterozygous, and 4 (3%) were ε4 homozygous. All patients had amyloid pathology confirmed by PET or cerebrospinal fluid before treatment; the result was available in the registry for 126 (81%). Among the 37 patients with quantitative amyloid PET, the mean (SD) Centiloid value was 80.1 (28.2) (range, 17.7-157.8). Baseline microhemorrhages were present in 16 of 109 patients (15%) with available pretreatment MRI.

Global CDR was missing for 58 patients (37%), 2 patients (1%) had a CDR of 2, and 1 had prior aducanumab exposure. Overall, 95 patients (61%) had a documented CDR of 0.5 to 1, a proportion that largely reflects missing CDR data rather than documented ineligibility. Baseline characteristics were similar between antibody groups, except for slightly greater medial temporal atrophy in the lecanemab group (P = .03). Paired follow-up data were insufficient to assess changes in MoCA scores at 6 and 12 months or in global CDR scores at 12 months.

### ARIA Incidence

ARIA occurred in 16 of 133 patients, a cumulative incidence of 12.0% (95% CI, 7.0%-18.8%) (Table 2 and Figure 2). ARIA-H occurred in 13 patients (9.8%; 95% CI, 5.3%-16.1%) and ARIA-E in 10 (7.5%; 95% CI, 3.7%-13.4%). Seven patients had concurrent ARIA-E and ARIA-H, 6 had isolated ARIA-H, and 3 had isolated ARIA-E. Three patients experienced a second episode of ARIA following the reintroduction of anti-amyloid therapy. Two were receiving donanemab and developed new ARIA lesions when treatment was resumed two months after resolution of the initial edema. The third patient initially developed both ARIA-E and ARIA-H during donanemab treatment and subsequently experienced a second episode of ARIA after switching to lecanemab. Incidence was similar with donanemab (12 of 99 [12.1%]) and lecanemab (4 of 34 [11.8%]). Among donanemab-treated patients evaluable for ARIA, the modified titration schedule was used in 95 and the standard schedule in 4. ARIA occurred in 11 of 95 patients (11.6%; 95% CI, 5.9%-19.8%) with modified titration and in 1 of 4 (25.0%; 95% CI, 0.6%-80.6%) with standard titration (P = .41); ARIA-E occurred in 5 of 95 (5.3%; 95% CI, 1.7%-11.9%) and 1 of 4 (25.0%; 95% CI, 0.6%-80.6%), respectively (P = .22).

**Figure 2.**
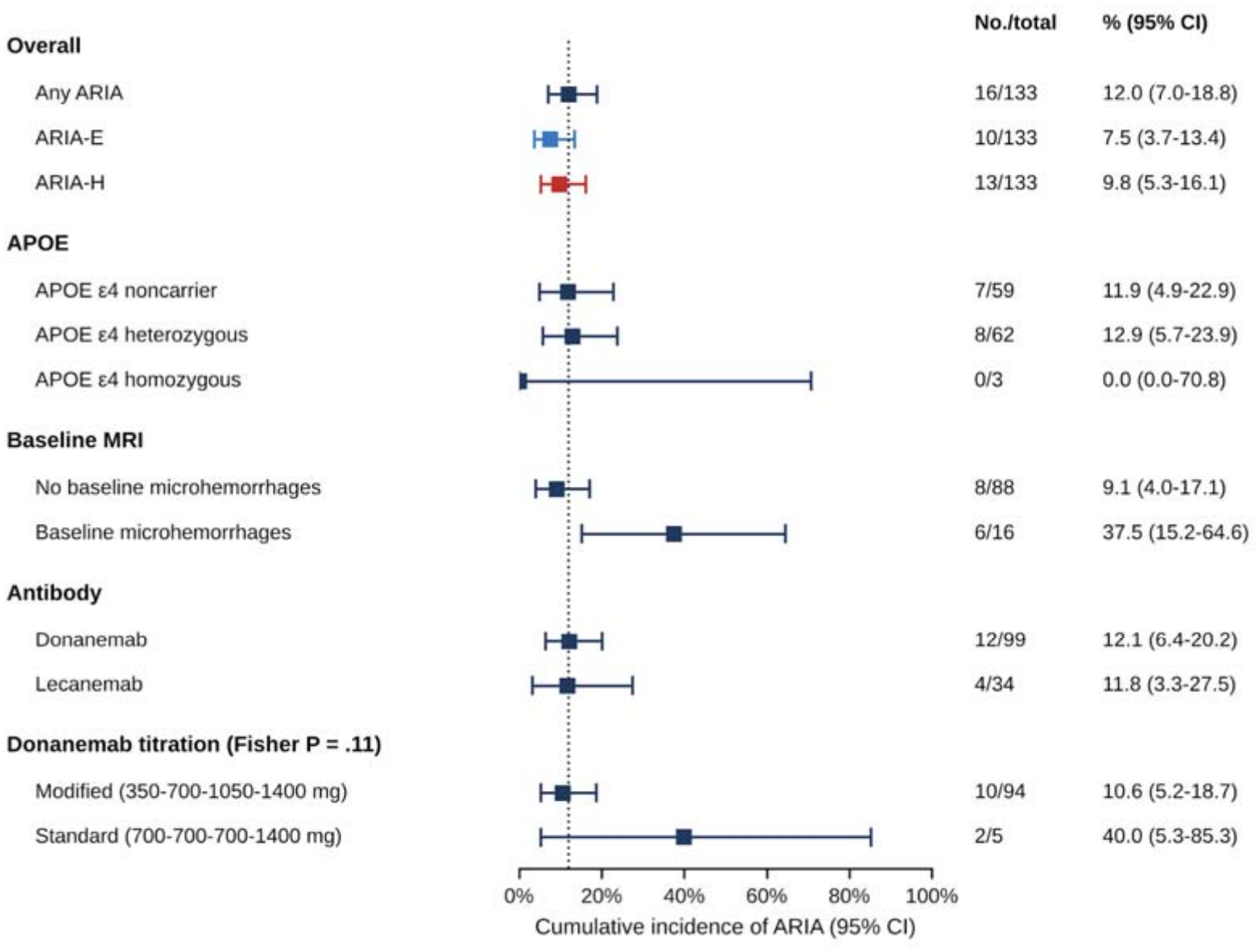
Cumulative Incidence of ARIA Overall and by Subgroup Squares indicate cumulative incidence; error bars, exact Clopper-Pearson 95% CIs. The dotted line indicates the overall incidence of any ARIA. ARIA-E is shown in blue and ARIA-H in red. The P value compares modified with standard donanemab titration (Fisher exact test).

**Table 2.** Cumulative Incidence of Amyloid-Related Imaging Abnormalities.

| **Outcome** | **No./total** | **% (95% CI)** |
|---|---|---|
| **Incidence** |  |  |
| Any ARIA | 16/133 | 12.0 (7.0-18.8) |
| ARIA-E | 10/133 | 7.5 (3.7-13.4) |
| ARIA-H | 13/133 | 9.8 (5.3-16.1) |
| **Severity and management** |  |  |
| Radiographically severe ARIA | 2/133 | 1.5 (0.2-5.3) |
| Treatment discontinued because of ARIA | 4/133 | 3.0 (0.8-7.5) |
| **By antibody (any ARIA)** |  |  |
| Donanemab | 12/99 | 12.1 (6.4-20.2) |
| Lecanemab | 4/34 | 11.8 (3.3-27.5) |
| **By donanemab titration** |  |  |
| Modified titration, any ARIA | 11/95 | 11.6 (5.9-19.8) |
| Modified titration, ARIA-E | 5/95 | 5.3 (1.7-11.9) |
| Standard titration, any ARIA | 1/4 | 25.0 (0.6-80.6) |
| Standard titration, ARIA-E | 1/4 | 25.0 (0.6-80.6) |

Denominator: patients with at least 3 evaluable follow-up MRI examinations (n = 133). 7 patients had concurrent ARIA-E and ARIA-H. 95% CIs are exact Clopper-Pearson intervals. Modified vs standard donanemab titration (Fisher exact test): any ARIA, P = .41; ARIA-E, P = .22. Severity graded radiographically (ARIA-H: >9 new microhemorrhages = severe). Abbreviations: ARIA-E, ARIA with edema/effusion; ARIA-H, ARIA with hemosiderin deposition; MRI, magnetic resonance imaging.

The infusion number at first ARIA detection was available for all 16 patients. First ARIA was detected by the third infusion in 10 patients (62.5%) and by the sixth in 14 (87.5%). The other two patients had their first ARIA detected after the eighth and fourteenth infusions, respectively. The detection after the eighth infusion occurred approximately 8 months (239 days) after treatment initiation. At the data lock, the number of infusions received by the 16 patients with ARIA was more than 6 in 13 patients, 6 in 2 patients, and 5 in 1 patient (median, 11.5; range, 5-77).

### Severity and Management

Most events were radiographically mild or moderate (Figure 3). Radiographically severe ARIA occurred in 2 patients (1.5%; 95% CI, 0.2%-5.3%), both treated with donanemab and both after the second infusion. One had isolated ARIA-H with 15 new microhemorrhages. The other had severe concurrent ARIA-E and ARIA-H with focal seizures and encephalopathy, which resolved without specific treatment.

**Figure 3.**
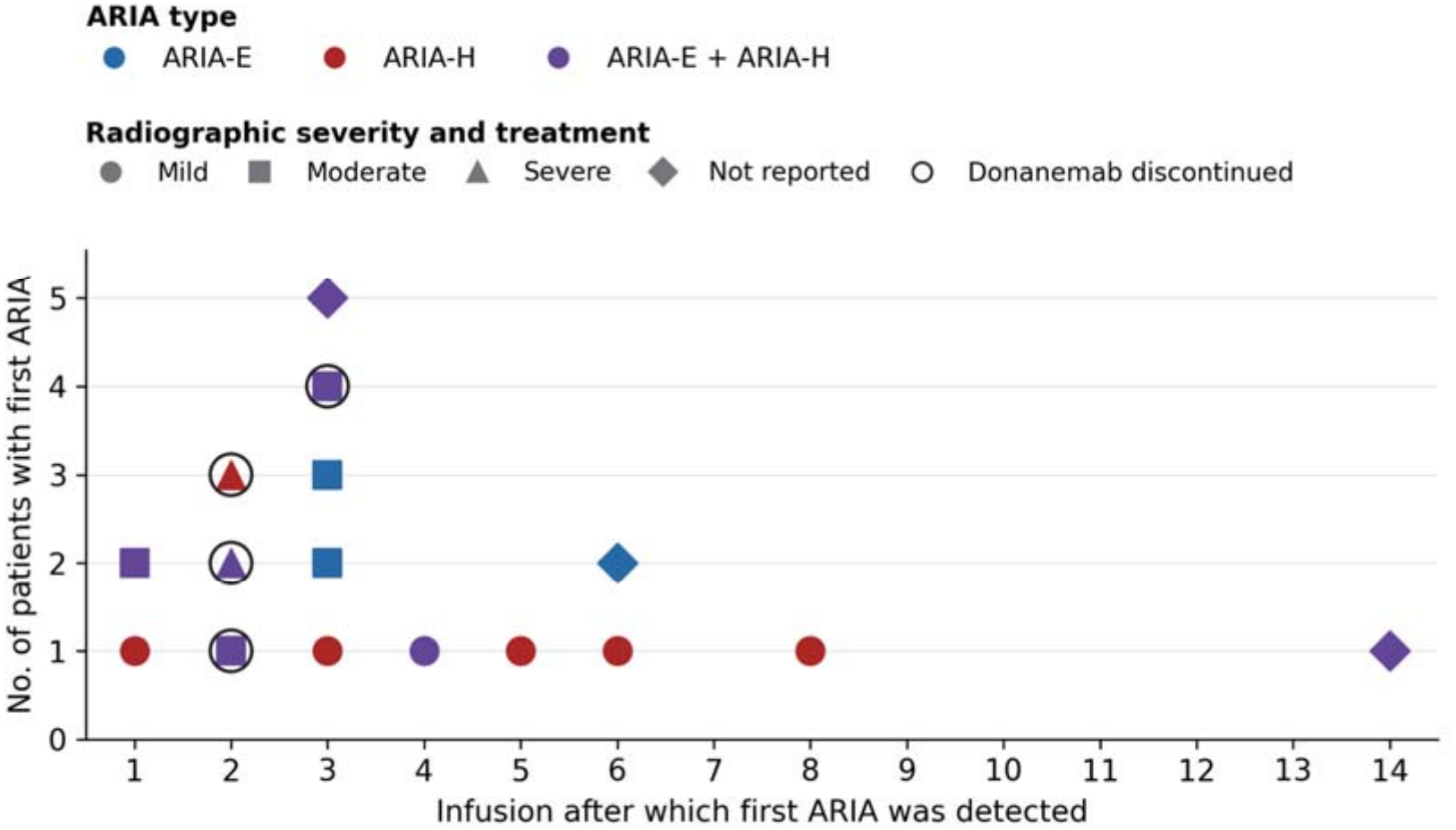
Timing and Severity of ARIA Events Each marker represents the first ARIA detection in one patient with an available infusion number. Color indicates ARIA type; shape indicates radiographic severity. Circled markers indicate patients who permanently discontinued donanemab because of ARIA.

Symptomatic status was documented for 7 patients with ARIA, 2 of whom were symptomatic: 1 with seizures and encephalopathy and 1 with headache. Four patients permanently discontinued donanemab because of ARIA (3.0% of 133 patients; 95% CI, 0.8%-7.5%). One of these patients subsequently initiated lecanemab. All other patients continued treatment, with serial MRI monitoring when ARIA-E was present. No deaths were recorded. Among symptomatic patients, symptoms resolved in all cases, with no apparent residual neurological deficits.

### Factors Associated With ARIA

In univariable Firth logistic regression, baseline microhemorrhages were the only factor associated with ARIA (OR, 5.86; 95% CI, 1.72-19.87; P = .005) (Table 3). ARIA occurred in 6 of 16 patients (38%) with baseline microhemorrhages vs 8 of 88 (9%) without. APOE ε4 carrier status was not associated with ARIA (OR, 1.14; 95% CI, 0.41-3.28; P = .81), and none of the 3 evaluable ε4 homozygous patients developed ARIA. Neither age (OR per year, 1.04; 95% CI, 0.96-1.13; P = .32) nor antibody type (lecanemab vs donanemab: OR, 1.03; 95% CI, 0.29-3.10; P = .96) was associated with ARIA. Sex, CDR, MMSE score, MoCA score, medial temporal atrophy, and Centiloid value did not differ significantly between patients with and without ARIA. Among 104 patients with documented presence or absence of baseline microhemorrhages, 2 had documented microhemorrhages without a recorded count. The proportion of patients with ARIA increased with the number of baseline microhemorrhages, from 8 of 88 (9%) with none to 2 of 9 (22%) with 1 and 4 of 5 (80%) with 2 or more (Figure 4). Each additional microhemorrhage was associated with higher odds of any ARIA (OR, 3.89; 95% CI, 1.80-10.57), ARIA-E (OR, 2.72; 95% CI, 1.38-6.22), and ARIA-H (OR, 4.63; 95% CI, 2.03-13.49) (Figure 5).

**Table 3.** Characteristics Associated With ARIA.

| **Characteristic** | **No ARIA (n = 117)** | **ARIA (n = 16)** | **OR (95% CI)** | **P value** |
|---|---|---|---|---|
| APOE ε4 carrier, No. (%) | 58 (52) | 9 (56) | 1.14 (0.41-3.28) | .81 |
| ε4 noncarrier, No. (%) | 54 (48) | 7 (44) | — | — |
| ε4 heterozygous, No. (%) | 55 (49) | 9 (56) | — | — |
| ε4 homozygous, No. (%) | 3 (3) | 0 (0) | — | — |
| **Baseline microhemorrhages, No. (%)** | **10 (11)** | **6 (43)** | **5.86 (1.72-19.87)** | **.005** |
| Age, median (IQR), y | 74 (70-79) | 77.5 (72.8-81.3) | 1.04 (0.96-1.13) | .32 |
| Lecanemab (vs donanemab), No. (%) | 30 (26) | 4 (25) | 1.03 (0.29-3.10) | .96 |
| Female, No. (%) | 69 (59) | 10 (67) | — | .78 |
| CDR 1 (vs 0.5), No. (%) | 28 (36) | 4 (36) | — | 1.00 |
| MMSE, median (IQR) | 24 (21-26) | 22 (17.5-23) | — | .09 |
| MoCA, median (IQR) | 22 (19-24) | 21.5 (15.3-23.8) | — | .59 |
| MTA score, median (IQR) | 1 (1-2) | 2 (1-2) | — | .60 |
| Centiloid, median (IQR) | 78.2 (60.3-97.2) | 104.5 (77.8-131.1) | — | .73 |

ORs from univariable Firth penalized logistic regression (prespecified predictors; age per 1-year increase); 95% CIs from profile penalized likelihood and P values from penalized likelihood ratio tests. For other variables, P values are from Fisher exact or Mann-Whitney U tests. Percentages are calculated among patients with available data. Centiloid values were available for only 2 patients with ARIA. No multivariable model was fitted because of the small number of events. Abbreviations: ARIA, amyloid-related imaging abnormalities; CDR, Clinical Dementia Rating; MMSE, Mini-Mental State Examination; MoCA, Montreal Cognitive Assessment; MTA, medial temporal lobe atrophy; OR, odds ratio.

**Figure 4.**
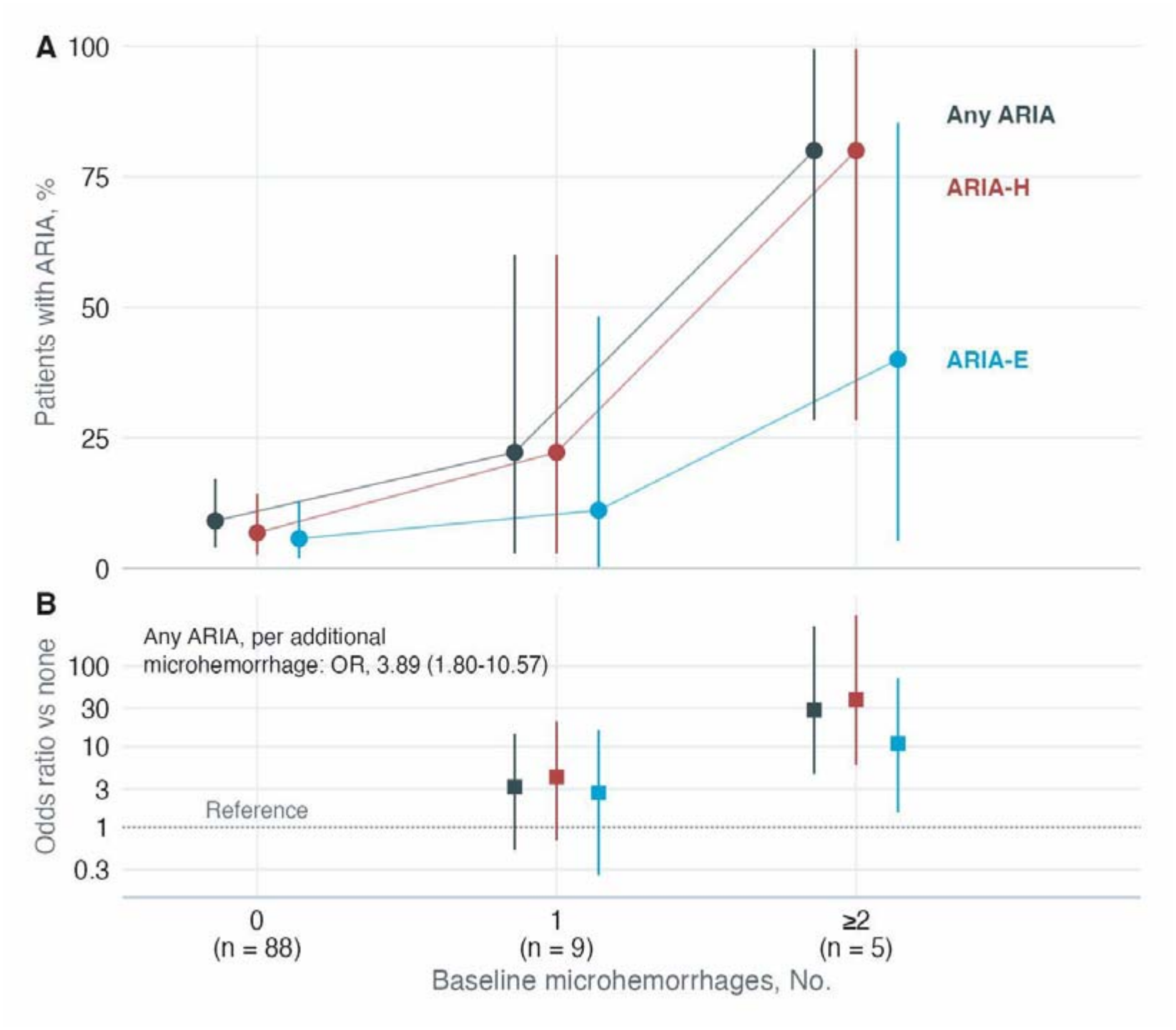
ARIA by Number of Baseline Microhemorrhages A, Proportion of patients with any ARIA, ARIA-H, and ARIA-E by number of baseline microhemorrhages; error bars indicate exact 95% CIs. B, Odds ratios compared with patients without baseline microhemorrhages (reference), log scale; error bars indicate 95% CIs. Microhemorrhage count was available for 102 of the 104 patients with documented presence or absence of baseline microhemorrhages. Two patients had documented microhemorrhages without a recorded count.

**Figure 5.**
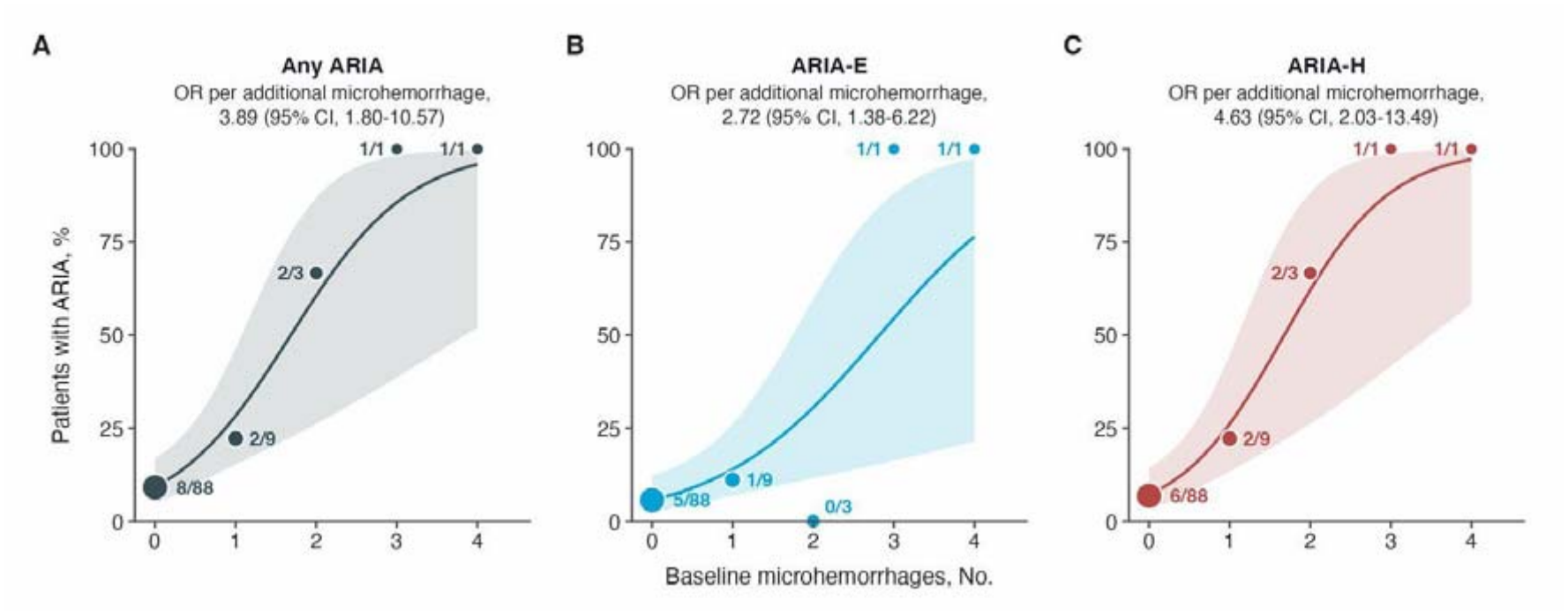
Modeled Probability of ARIA According to the Number of Baseline Microhemorrhages Curves show the predicted probability of A, any ARIA, B, ARIA-E, and C, ARIA-H from univariable logistic regression with the number of baseline microhemorrhages as a continuous predictor; shaded areas indicate 95% CIs. Points show observed proportions (No. with ARIA/No. of patients), with point size proportional to the number of patients.

### Other Adverse Events and Premedication

Data on non-ARIA adverse events were documented for 79 of 155 patients (51%). Of these 79, 17 (22%) had at least 1 non-ARIA adverse event (Table 4). The most frequent category was infusion-related and hypersensitivity reactions, in 8 patients (10%): skin rash in 2; flushing, warmth, tachycardia, and dyspnea during infusion in 1; a flu-like reaction in 1; an infusion reaction without specified symptoms in 1; a moderate allergic reaction in 1; fever in 1; and chills in 1. The most common management was prolongation of the infusion time (5 patients), followed by antihistamines (3) and corticosteroids (1); the remaining 2 were managed with observation, and no infusion reaction was reported to have led to treatment discontinuation.

**Table 4.**
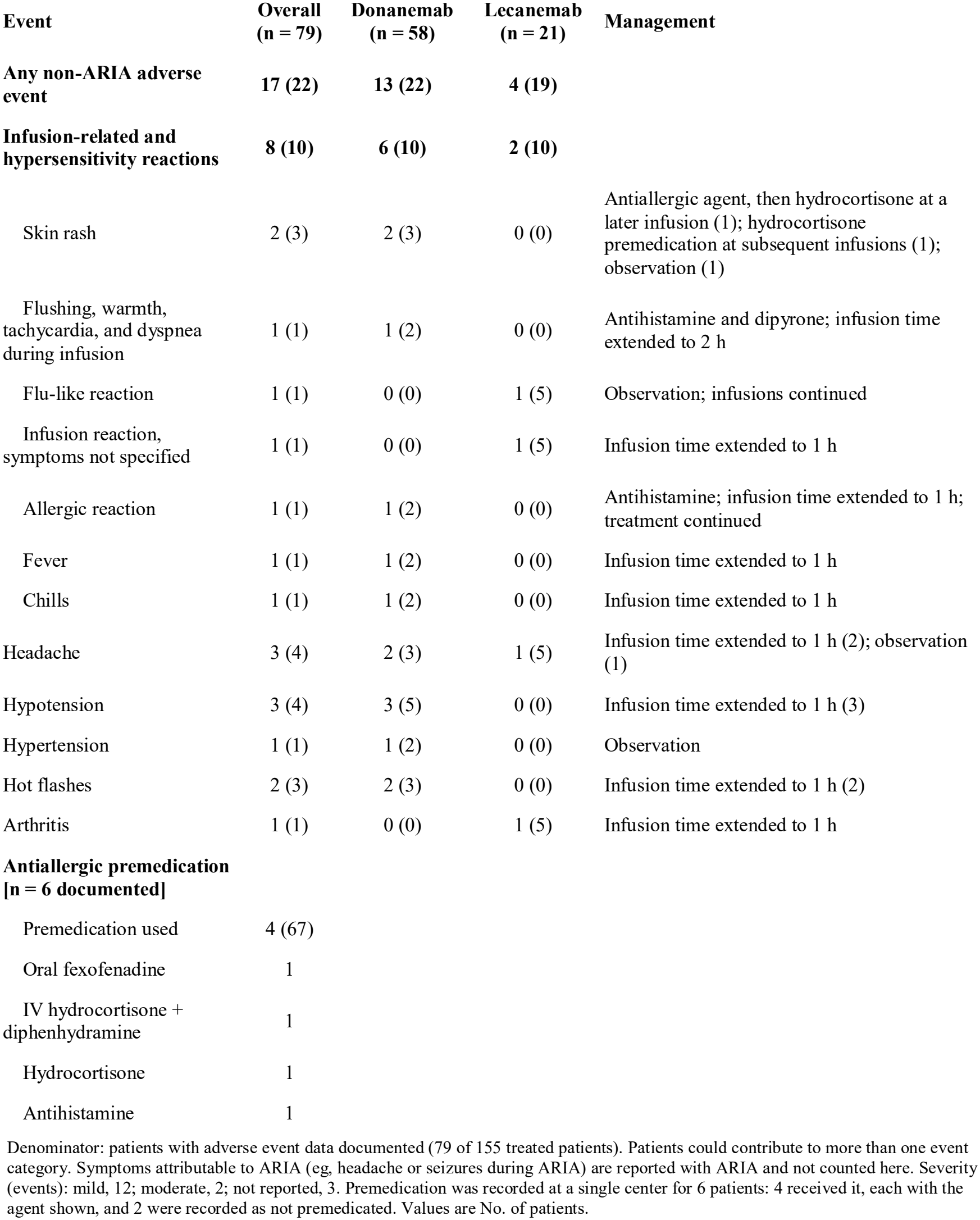
Non-ARIA Adverse Events and Antiallergic Premedication.

| **Event** | **Overall (n = 79)** | **Donanemab (n = 58)** | **Lecanemab (n = 21)** | **Management** |
|---|---|---|---|---|
| **Any non-ARIA adverse event** | **17 (22)** | **13 (22)** | **4 (19)** |  |
| **Infusion-related and hypersensitivity reactions** | **8 (10)** | **6 (10)** | **2 (10)** |  |
| Skin rash | 2 (3) | 2 (3) | 0 (0) | Antiallergic agent, then hydrocortisone at a later infusion (1); hydrocortisone premedication at subsequent infusions (1); observation (1) |
| Flushing, warmth, tachycardia, and dyspnea during infusion | 1 (1) | 1 (2) | 0 (0) | Antihistamine and dipyrone; infusion time extended to 2 h |
| Flu-like reaction | 1 (1) | 0 (0) | 1 (5) | Observation; infusions continued |
| Infusion reaction, symptoms not specified | 1 (1) | 0 (0) | 1 (5) | Infusion time extended to 1 h |
| Allergic reaction | 1 (1) | 1 (2) | 0 (0) | Antihistamine; infusion time extended to 1 h; treatment continued |
| Fever | 1 (1) | 1 (2) | 0 (0) | Infusion time extended to 1 h |
| Chills | 1 (1) | 1 (2) | 0 (0) | Infusion time extended to 1 h |
| Headache | 3 (4) | 2 (3) | 1 (5) | Infusion time extended to 1 h (2); observation (1) |
| Hypotension | 3 (4) | 3 (5) | 0 (0) | Infusion time extended to 1 h (3) |
| Hypertension | 1 (1) | 1 (2) | 0 (0) | Observation |
| Hot flashes | 2 (3) | 2 (3) | 0 (0) | Infusion time extended to 1 h (2) |
| Arthritis | 1 (1) | 0 (0) | 1 (5) | Infusion time extended to 1 h |
| **Antiallergic premedication [n = 6 documented]** |  |  |  |  |
| Premedication used | 4 (67) |  |  |  |
| Oral fexofenadine | 1 |  |  |  |
| IV hydrocortisone + diphenhydramine | 1 |  |  |  |
| Hydrocortisone | 1 |  |  |  |
| Antihistamine | 1 |  |  |  |

Denominator: patients with adverse event data documented (79 of 155 treated patients). Patients could contribute to more than one event category. Symptoms attributable to ARIA (eg, headache or seizures during ARIA) are reported with ARIA and not counted here. Severity (events): mild, 12; moderate, 2; not reported, 3. Premedication was recorded at a single center for 6 patients: 4 received it, each with the agent shown, and 2 were recorded as not premedicated. Values are No. of patients.

Other events were headache (3 patients [4%]), hypotension (3 [4%]), hot flashes (2 [3%]), hypertension (1 [1%]), and arthritis (1 [1%]); infusion time was prolonged for all patients with hypotension, hot flashes, or arthritis and for 2 of the 3 with headache. Twelve events were mild and 2 were moderate, and severity was not reported for 3. Antiallergic premedication was documented at a single center for 6 patients, 4 of whom received it: oral fexofenadine (1), intravenous hydrocortisone with diphenhydramine (1), hydrocortisone (1), and an antihistamine (1).

### Sensitivity Analyses

Restricting the analysis to patients with an amyloid PET or CSF result available in the registry yielded an ARIA incidence of 11.8% (14 of 119; 95% CI, 6.6%-19.0%), and restricting it to patients with a documented CDR of 0.5 to 1 yielded an incidence of 12.4% (11 of 89; 95% CI, 6.3%-21.0%). Both estimates were consistent with the primary analysis.

### Comparison With Pivotal Trials and Time to ARIA

Crude ARIA-E and ARIA-H frequencies were lower than in the pivotal trials with donanemab (6.1% and 11.1% vs 24.0% and 31.4% in TRAILBLAZER-ALZ 2)^22^ and similar or lower with lecanemab (11.8% and 5.9% vs 12.6% and 17.3% in CLARITY AD).^23^ In the time-to-event analysis (96 patients with a recorded first-infusion date or known ARIA timing), the cumulative incidence of ARIA at 6 months was 18.3% (95% CI, 8.4%-28.3%) with donanemab and 3.8% (95% CI, 0.0%-11.2%) with lecanemab (log-rank P = .17).

## Discussion

To our knowledge, this is the first multicenter clinical cohort study reporting real-world safety and treatment patterns of anti-amyloid monoclonal antibodies in patients treated in Brazil. It includes 155 patients treated with donanemab or lecanemab in private memory centers in São Paulo, Rio de Janeiro, and Rio Grande do Sul, during the early period of clinical availability of these therapies in Brazil.^10,11^ It adds to a rapidly growing body of real-world evidence from North America, Europe, and Asia,^2–8^ from which Latin America has so far been largely absent.^9^

Brazil has a multiracial population with substantial genomic diversity and admixture.^24^ Access to specialized care varies across regions and socioeconomic groups, within a health system in which private services operate alongside the publicly funded Sistema Único de Saúde (SUS).^25^ This registry provides an early account of anti-amyloid treatment in Brazilian private memory centers and adds evidence from Latin America, a region with a high and growing dementia burden^26,27^ that remains underrepresented in real-world studies.^2–9^

During the available follow-up, amyloid-related imaging abnormalities (ARIA) were observed in 12.0% of patients, and ARIA-E was observed in 7.5%. The observed frequency of ARIA was lower than that reported in the pivotal trials and in real-world series from North America and Europe,^3–6,22,23^ although lower rates have been reported in Japan and China.^7,8^ Most events were radiographically mild or moderate. Fourteen of 16 first ARIA detections (87.5%) occurred by the sixth infusion. Most patients with ARIA had nonetheless already received more than 6 infusions when they entered the analysis (13 of 16), having thus passed the early interval in which first detection clustered and completed most of the MRI surveillance specified in the product labels. Four patients permanently discontinued donanemab because of ARIA, and one subsequently initiated lecanemab. Baseline microhemorrhages were the only factor associated with ARIA in exploratory univariable analyses.

Four factors may have contributed to the lower observed frequency of ARIA. First, APOE ε4 homozygotes, the genotype group at highest risk of ARIA, were markedly underrepresented in our cohort. Second, nearly all donanemab-treated patients received the modified titration schedule, which reduced ARIA-E in TRAILBLAZER-ALZ 6.^28^ Third, follow-up was short and safety MRI surveillance was incomplete, limiting the opportunity to detect ARIA. Fourth, treatment was initiated in a highly selected population with access to private memory centers. High educational attainment illustrates this selection, and baseline health and comorbidity profiles may differ from those of the broader population. Differences in clinical stage, including the relative proportions of mild cognitive impairment and mild dementia, may also affect comparisons with TRAILBLAZER-ALZ 2, although their contribution to the observed ARIA frequency is uncertain.^22^ Four patients (3%) were APOE ε4 homozygous, compared with about 17% in the pivotal trials, reflecting routine pretreatment genotyping and the Anvisa labels, which restrict both antibodies to noncarriers and heterozygotes;^10,11^ two of these homozygous patients nonetheless received donanemab and two received lecanemab. That restriction reflects the steep genotype-dependent gradient in ARIA risk observed in the pivotal trials: with donanemab, ARIA-E occurred in 15.7% of noncarriers, 22.8% of heterozygotes, and 40.6% of homozygotes, and ARIA-H followed the same pattern (18.9%, 31.0%, and approximately 50%);^22,29,30^ with lecanemab, the corresponding ARIA-E rates were 5.4%, 10.9%, and 32.6%, and symptomatic ARIA-E affected 9.2% of homozygotes compared with less than 2% of the other groups.^23,31,32^

The small number of APOE ε4 homozygotes and ARIA events limited our ability to assess genotype-specific risk. The absence of an association with ε4 carrier status in our cohort does not argue against ε4 as a risk factor.^30,32,33^. APOE ε4 has also been associated with microglial activation.34 ARIA was first recognized in trials of earlier anti-amyloid antibodies, in which the ε4 allele and antibody dose emerged as the main determinants of risk.^35–38^ Pretreatment genotyping, recommended by appropriate use guidance for lecanemab and donanemab,^17,18,39^ proved feasible in private practice despite limited reimbursement in Brazil.

Patient selection also departed from the trials in a few cases. Of the 120 patients with a documented clinical diagnosis, 2 (2%) were treated with a diagnosis of logopenic variant primary progressive aphasia (lvPPA).^40^ lvPPA is the language presentation most strongly associated with underlying Alzheimer disease pathology, and most patients with lvPPA are amyloid positive.^41^ Under biological definitions of Alzheimer disease, these patients have the same disease as those with amnestic presentations, and anti-amyloid therapy targets the same pathology.^42^ However, the pivotal trials enrolled patients with mild cognitive impairment or mild dementia due to Alzheimer disease defined largely by amnestic criteria,^22,23,43,44^ and nonamnestic phenotypes were not specifically represented. As a result, efficacy and safety data for atypical presentations are lacking, and clinicians must rely on biomarker confirmation and judgment.

For comparison, trial rates were 24.0% for ARIA-E and 31.4% for ARIA-H with donanemab in TRAILBLAZER-ALZ 2,22 and 12.6% and 17.3% with lecanemab in CLARITY AD,^23^ with similar or higher rates in earlier phase 2 studies.^45,46^ Nearly all donanemab-treated patients in our cohort (116 of 121 [96%]) received the modified titration, and ARIA-E occurred in 5 of 95 evaluable patients on this schedule (5.3%), which likely contributes to our low ARIA-E rate; only 4 patients received the standard schedule, too few for a meaningful comparison. In contrast, the main risk factor matched international data. Baseline microhemorrhages were strongly associated with ARIA, which occurred in 6 of 16 patients (38%) with microhemorrhages vs 8 of 88 (9%) without, consistent with prior evidence linking preexisting microhemorrhages to ARIA risk.^30,32,37,47,48^

The cognitive instruments used for eligibility and monitoring raise specific issues in Brazil. The MMSE and MoCA^49,50^ are strongly influenced by education, and Brazilian normative data require education-adjusted cutoffs.^13–16^ In a country where 14.9% of adults 60 years and older are illiterate and educational attainment remains heterogeneous,^51^ the score ranges used for trial eligibility, such as an MMSE score of 20 to 28 in TRAILBLAZER-ALZ^2,22^ cannot be applied without adjustment. A low score in a person with little schooling may overestimate disease stage, and a normal score in a highly educated person may hide clinically meaningful decline.^13–16^ In our cohort, 8 of 44 patients (18%) with an available MMSE score were below the lower eligibility bound of the donanemab trial.

These findings reflect early treatment experience in Brazilian private memory centers. During the study period, all participating sites provided treatment in private memory services. Among patients with documented educational attainment, 94% had a university degree, a profile distinct from that of the broader older Brazilian population.^51^ Low educational attainment is also one of the main modifiable risk factors for dementia and accounts for a larger share of dementia risk in Latin America than in high-income countries.^52,53^ As access expands, patients evaluated for treatment may differ in schooling, comorbidity burden, and access to serial MRI. These differences limit the generalizability of the observed safety findings and support interpreting cognitive scores alongside education-adjusted norms, functional status, and biomarker findings.^13–16^

Population-based studies indicate that only a small fraction of older adults with cognitive impairment meet trial-based eligibility criteria.^54^ As access expands, eligibility and monitoring will need to rely on education-adjusted cognitive norms and, ideally, on functional and biomarker staging rather than screening test cutoffs alone. Future registries should collect educational attainment systematically and should be built through regional collaborations such as those already established in Latin America,^55^ where implementation of these therapies faces specific structural barriers.^9^

Limitations include the retrospective design, missing clinical data, potential underreporting of adverse events, and short and variable follow-up with incomplete safety MRI surveillance. MRI scans were read locally, and infusion number was used to estimate the timing of ARIA detection when MRI dates were unavailable. The small number of events limited risk-factor analyses to univariable models, and recruitment from private memory centers limited generalizability.

## Conclusion

In this first Brazilian multicenter registry of anti-amyloid therapy, ARIA was observed in 12.0% of patients with available safety MRI data. Baseline microhemorrhages were associated with ARIA in exploratory analyses. Longer follow-up with standardized MRI surveillance and broader recruitment across Brazil’s public and private health services will help determine how these findings apply as access expands.

## Data Availability

All data produced in the present work are contained in the manuscript

